# Assessing the impact of research capacity-strengthening: Lessons learned from PAMAfrica activities in sub-Saharan Africa

**DOI:** 10.64898/2026.12.23.26371335

**Authors:** Yiqi Liu, Ian Jones, Montserrat Blázquez-Domingo, Nuria Casamitjana, Eusebio Macete, Helen Demarest, Thomas Nyirenda

## Abstract

The Portfolio Approach to Developing the Next Generation of Malaria Treatments for Africa (PAMAfrica) programme (2020-2025) was coordinated by Medicines for Malaria Venture (MMV) and co-funded by the second European & Developing Countries Clinical Trials Partnership (EDCTP2) programme, supported by the European Union and the Swedish Agency for Development Cooperation. Alongside its three landmark clinical trials of novel antimalarial treatments, PAMAfrica organised capacity-strengthening activities at partner institutions across sub-Saharan Africa. The aims were to strengthen human capacity, ensure that clinical trials complied with International Council for Harmonisation Good Clinical Practice (ICH-GCP) standards and advance African scientific research leadership. Activities included support for master’s and PhD students and short-term training courses to build technical skills and scientific competencies. To refine training and inform future capacity-strengthening efforts, multiple evaluations were undertaken during and after the programme: (1) participant surveys immediately after each course; (2) mid-project interviews and discussions with students; (3) an end-of-programme evaluation based on feedback and reflective discussions among consortium members; and (4) post-programme surveys of students, training participants, and institutional leaders in sub-Saharan Africa. Overall, the evaluation indicated positive impacts on participants’ knowledge and skills, confidence, and professional development, with many reporting that they had applied new skills at work. Participants also reported sharing knowledge and skills with colleagues, suggesting benefits extending beyond those directly trained. Feedback from institutional leaders indicated general improvements in research capacity, including the ability to participate in additional research and attract further funding. While exploratory in nature, the evaluation offers insights into the potential longer-term impacts of capacity-strengthening activities and approaches to assessing them. The findings can serve as a benchmark for similar initiatives, although further work is needed to develop a robust and standardised framework for evaluating research capacity-strengthening activities.

**What is already known:** Research capacity-strengthening, including short-term training courses, placements and longer-term master’s and PhD studentships, and postdoctoral fellowships, is central to many clinical research projects based in low- and middle-income countries (LMICs). A wide range of approaches are taken to evaluate the short- and long-term outputs, outcomes, and impact of these activities. Evaluations focus on a range of outcomes, including short-term learning objectives, perceptions of strengthened competencies, and longer-term impacts on, for example, scientific productivity (as assessed by publication record). There is currently no consensus on the optimal approach for evaluation of research capacity-strengthening initiatives.

**What this study adds:** Using the PAMAfrica programme’s capacity-strengthening activities as a case study, this study has explored possible ways to assess the impact of capacity-strengthening activities on individuals and institutions. It has drawn on evaluations carried out during the course of the programme as well as a survey instrument designed post-programme to explore longer-term impacts on training participants, master’s and PhD students, and institutions.

**How this study might affect policy or practice:** Based on the PAMAfrica experience, a set of recommendations is made to enhance the design and implementation of capacity-strengthening activities. In addition, the study suggests a range of steps that could be taken to establish a more coherent and standardised approach for assessing clinical research capacity-strengthening initiatives in LMICs. The study is designed to stimulate further discussion among global health researchers, funders, policymakers and implementers involved in designing, supporting and evaluating similar programmes, including how they could apply these insights in practice.

## BACKGROUND

Capacity strengthening has been a central element of many global health research programmes over the past decades. The European & Developing Countries Clinical Trials Partnership (EDCTP), a major funder of clinical research on poverty-related infectious diseases in sub-Saharan Africa, has placed capacity strengthening at the core of its funding approach^1^, through dedicated funding schemes and by integrating capacity strengthening into all EDCTP-funded clinical research projects. In part, this reflects the need to ensure that institutions in sub-Saharan Africa develop the infrastructure and workforce to conduct high-quality clinical studies. Over the longer term, it demonstrates a commitment to strengthening the research base in sub-Saharan African countries so they can design, manage and lead a wider range of clinical studies, addressing the current imbalance that sees the region account for 25% of the global disease burden while carrying out around 2% of the world’s clinical trials^2^.

Clinical research capacity strengthening covers **infrastructure**, including provision of specialist equipment and upgrading of laboratory and/or clinical facilities, and **human capacity**, for example through short-term training, longer-term educational programmes, placements in academic or industry settings, or networking initiatives. The EDCTP strategy also focuses on **system-level** capacity strengthening, including development of an enabling environment for clinical research, for example through support to strengthen the activities of national regulatory authorities, national research ethics committees and institutional review boards.

The PAMAfrica programme ran from 2020 to 2025 to advance a portfolio of next-generation antimalarial treatments. It was coordinated by Medicines for Malaria Venture (MMV) and co-funded by the second EDCTP programme (EDCTP2), supported by the European Union and the Swedish International Development Cooperation Agency (Sida). The consortium included public and private partners, including five African research institutes - Centre de Recherches Médicales de Lambaréné (CERMEL, Gabon), Centro de Investigação em Saúde de Manhiça (CISM, Mozambique), Clinical Research Unit of Nanoro (IRSS-CRUN, Burkina Faso), Groupe de Recherche Action en Santé (GRAS, Burkina Faso), Infectious Diseases Research Collaboration (IDRC, Uganda), and four European partners in addition to MMV - Barcelona Institute of Global Health (ISGlobal, Spain), Merck KGaA (Germany), Novartis Pharma AG-Basel (Switzerland), and University of Tübingen (Germany).

Alongside its clinical trials, PAMAfrica included a capacity-strengthening workstream, focused on developing human capacity at participating institutions in sub-Saharan Africa. The workstream was co-led by CISM and MMV. Over the course of six years, it delivered short-term training courses in eight areas, namely Good Clinical Practice (GCP), Good Clinical Laboratory Practice (GCLP), Site Quality Management System (QMS), Scientific Writing, Scientific Management, Clinical Research Ethics, Microscopy, and Communication Skills, some of which were delivered in multiple iterations (Table 1). In parallel, it supported long-term training for five PhD and six master’s students. Four PhD candidates were supported by the University of Tübingen in Germany, and one by the University of Barcelona in Spain. The candidates were supervised by malaria research experts from both their home institution and host university. Four master’s students were enrolled in the sub-Saharan Africa Consortium for Advanced Biostatistics training programme, led by the Wits University in South Africa, and two were hosted by the Makerere University in Uganda.

**Table 1:** Summary of training courses organised by the PAMAfrica programme.

| **Course** | **Organiser** | **Focus** | **Format** | **Times run** | **Participants** | **Evaluation** | **Lessons learned** |
|---|---|---|---|---|---|---|---|
| Good Clinical Practice (GCP) and Good Clinical Laboratory Practice (GCLP) – in person and virtual | CISM | To provide participants with sufficient GCP/GCLP knowledge and understanding to enable them to apply GCP/GCLP principles and requirements in their clinical research activities. | Off-the-shelf digital training packages requiring between 4 to 6 hours to complete and an additional 30 minutes for the final test.<br>At the request of sites, a GCP/GCLP train the trainer workshop was held in Mozambique in 2023, and on-site GCP training in Burkina Faso in 2025, which complemented the content of the online courses and provided opportunities to address specific questions tailored to the sites and the PAMAfrica studies. | Multiple | 391 (in-depth training on GCP and GCLP guidelines conducted at c. 20 participating sites) | Monitoring of participation.<br>Informal feedback from participants. | A training licence was distributed to some sites but not used or not completed by the participants. A robust mechanism for follow-up and monitoring may be needed if GCP and GCLP training is delivered in this format. |
| Site Quality Management System (QMS) | Sandjaw Clinical Research Ltd, on behalf of MMV | To provide practical solutions for how to establish a basic, compliance QMS including development of a quality policy, quality manual and writing standard operating procedures and guidelines. | Fully online. | Multiple | 313 (quality managers, study coordinators, principal investigators, internal monitors, laboratory leads at study sites) | Monitoring of participation.<br>Informal feedback from participants | Participants identified a range of additional training needs, including training for internal auditors and internal quality managers, and for a variety of technical QMS-related activities. |
| Scientific Writing I | ISGlobal | Effective science writing for scientific and other audiences. | Weekly seminars and offline work over six weeks (30 hours total). | Twice | (1): 15 registrants<br>(2): 18 registrants (12 completers) | Post-course survey.<br>Team discussions.<br>Main findings:<br>o Overall, course was felt to be useful for participants’ work (4.57/5) and studies (4.46/5).<br>o The course significantly improved participants’ writing skills for various kinds of output.<br>o Many participants reported feeling more confident in scientific writing after the course.<br>o Networking opportunities were also appreciated | Partial participation was the main challenge. For future trainings, site PIs could be invited to join some of the live webinars or act as tutors. |
| Scientific Writing II | ISGlobal | Enhancing writing quality and clarity, learning and putting into practice key scientific writing techniques, including revision strategies, literature appraisal and navigating the journal submission process, while working on manuscript drafts. | Weekly webinars and offline work over six weeks (15 hours total). | Once | Early and mid-career researchers, project managers; seven participants from three countries. | Post-course survey.<br>Team discussions.<br>Main findings:<br>o Overall, the course was felt to be useful for participants’ work (4.67/5) and studies (4.67/5).<br>o Participants reported that their science writing skills had improved (57%) or very much improved (43%). | More focus could be given to community strengthening; potentially, longer and more in-depth courses could be offered to refine science writing skills. |
| Scientific Management | ISGlobal | Understanding of scientific governance, management and leadership for research institutions. | Self-paced online exercises and case studies plus one weekly live session during the 5 weeks of the course. | Twice | Institution researchers and support staff.<br>2022: 43 participants from four sites; 10 completed at least one activity. Webinars were well attended in most countries.<br>2024: 24 participants. | Team discussions.<br>Main findings:<br>o Feedback from participants was very positive on quality of available materials, interactive teaching methods, and the engagement of outstanding leaders and experts as facilitators.<br>o Participation in self-paced activities was generally low. | To encourage greater levels of engagement, certification should require a certain level of participation and completion of a set number of activities.<br>PIs could be engaged to reinforce importance of engaging fully with course. |
| Clinical Research Ethics | ISGlobal | Foundations of clinical research ethics, role of ethics committees and practical ethical review processes. | Four live sessions over a two-week period, with self-paced exercises after the first two sessions (20 hours total) | Once | National Ethics Committee (NEC) and institutional review board (IRB) members and researchers; in practice, most participants were junior researchers. 56 registrants from seven countries; 47 (83.9%) completed the course. | Post-course survey after each session. Team discussions.<br>Overall satisfaction with course: 4.4/5. | o Involve local principal investigators earlier to help identify local needs and engage local NEC/IRB members as facilitators.<br>o Ensure that activities are more clearly embedded and seen as part of the overall project.<br>o Potentially convert to a fully online and self-paced course to allow more flexibility, followed by a face-to-face meeting to facilitate exchange and consolidate learning.<br>o Coordinate ethics training across programmes to standardise approaches and to minimise duplication of resource development. |
| Microscopy | Swiss TPH on behalf of Novartis | Practical microscopy training for project staff. | Single three-hour virtual session. | Three | 57 | Post-course survey after first training session. All four participants reported that the training was very helpful. | – |
| Communication Skills | MMV | Social media and presentation skills workshops for PAMAfrica and SINDOFO students | Online interactive workshops facilitated by MMV communication experts. | Once | 11 (social media)<br>26 (presentation skills) | – | – |

PAMAfrica also collaborated on capacity strengthening activities with SINDOFO, a related research consortium funded under the same EDCTP2 programme. Four PhD candidates were supported by SINDOFO. Where feasible, the two consortia shared training resources at no additional cost and brought their PhD students together for joint learning and exchanges.

### Evaluating Impact

As the PAMAfrica programme concluded in 2025, its scientific achievements are apparent in the successful completion of three landmark clinical trials: CALINA^3^, KARISMA, and CAPTURE-1^4^. The PAMAfrica consortium also sought to evaluate its capacity-strengthening activities. However, methodologies for evaluating such activities, particularly their longer-term impact, are less well established.

Evaluation of training activities typically focuses on **short-term feedback** from participants, often augmented by qualitative studies like interviews or focus group^5,6^. Whether learning outcomes were achieved can be assessed through **pre- or post-event assessments** of knowledge, for example through quizzes or tests^7,8^, or of participants’ perceptions and confidence in carrying out functions that were the focus of training^9^. Although such efforts can provide useful feedback on the perceived value and areas of improvements for training activities, they say little about the longer-term ‘downstream’ impact. Furthermore, a narrow focus on knowledge assessment can overlook other potential benefits on individuals and contributions to institutional capacities.

We reviewed evaluations conducted during the PAMAfrica programme, carried out a post-programme evaluation, and synthesised lessons for future initiatives. We also examined evaluation challenges, which could underpin the development of more standardised monitoring and evaluation approaches of such activities, including agreed indicators for outputs, outcomes and impact, and how to assess attribution.

### METHODOLOGY

The study was a retrospective practice-based evaluation, drawing on multiple sources of qualitative and quantitative data collected during and after the programme. Four types of evaluation activities were conducted:

1. **Post-course participant surveys:** During the programme, training courses were evaluated individually, mostly through post-course participant surveys and reflective team discussions. When courses were run more than once, learnings were used to improve course content and delivery.
2. **Mid-project interviews and group discussions with students**: The experiences of master’s and PhD students were explored through interviews by an MMV staff member in 2023, written feedback in 2025 and discussions at Consortium meetings, including a session held at the 12^th^ EDCTP Forum in Rwanda in 2025.
3. **End-of-programme review:** In 2025, the Consortium held a series of reflective discussions on overall programme design and implementation. The findings were documented in an internal lesson learned report and shared with all Consortium members.
4. **Post-programme surveys:** To explore longer-term impacts, three surveys were developed between March and August 2026, targeting master’s and PhD students (**‘students’**), participants in short-term training activities (**‘trainees’**), and **institutional leaders**. Separate surveys were developed for these three groups to reflect their different experiences and perspectives, with questions aligned across the student and trainee surveys wherever possible.

**Survey development** was informed by a **theory of change** in which capacity strengthening enables individuals and institutions to participate in and lead studies to recognised international standards^1^. Surveys were developed with input from the Global Health EDCTP3 programme^i^ and were designed to align with the capacity-strengthening section of its monitoring and evaluation (M&E) framework^10^, as well as relevant frameworks including the shortened version of the Clinical Research Appraisal Inventory (CRAI-12)^11^ and the ESSENCE planning, monitoring and evaluation framework^12^. ESSENCE on Health Research is a cross-funder initiative to coordinate, harmonise and enhance capacity-strengthening initiatives, based on recognised good practice in development assistance^13^. Given the evaluation’s focus, patient and public involvement were not included in this research.

### Participation and distribution

Eligible students and trainees were identified through programme records of studentships and training participation. To increase the sample size, eligible participants from the SINDOFO Consortium were also included. Institutional leaders were identified based on their roles in overseeing PAMAfrica activities at participating research institutions and their knowledge of institutional capacity-strengthening efforts. The surveys were distributed electronically to 15 students, 390 trainees, and six institutional leaders in September 2026.

### Survey content

The three surveys are provided in supplementary material. For individuals, surveys explored impacts on:

- Personal and professional development (knowledge, skills, networking).
- Personal growth and development (confidence, motivation).
- Performance and progression (job effectiveness, career development, likelihood of continued working in sub-Saharan Africa and on infectious disease).
- Understanding of research (students only).
- Diffusion of knowledge/skills to others.
- Overall experience.

The institutional survey explored leaders’ perceptions of the importance of PAMAfrica’s capacity strengthening activities to institutional performance, areas and functions strengthened, enablers and obstacles affecting the sustainability of newly built capacity, and general reflection.

### Data analysis

The post-programme data analysis was led by a researcher who was not directly involved in implementing PAMAfrica or SINDOFO’s capacity-strengthening activities. Quantitative survey responses were summarised using descriptive statistics, including frequencies, percentages and mean scores for Likert-scale questions. Results were analysed separately for students, trainees and institutional leaders. Open-ended responses were reviewed to identify recurring themes relating to perceived benefits, challenges and longer-term outcomes. Findings from the different evaluation activities were considered together to identify common lessons and areas of agreement or difference. We used the CHEcklist for Reporting Results of Internet E-Surveys (CHERRIES) in the report of the surveys^14^.

## RESULTS

### Post-course participant surveys

The COVID-19 pandemic shifted most planned in-person training online. Like much of the research community, the PAMAfrica team had limited experience with virtual training and initially focused on how to engage participants more effectively. Participants generally found the courses well organised and useful (Table 1). A key challenge was low completion of courses involving exercises and group sessions over several weeks.

### Mid-project interviews and group discussions with students

In interviews, group discussions and written feedback, students were mostly positive. They valued host university support, opportunities to network and collaborate, and mentorship from senior scientists. They highlighted the Consortium’s annual meetings as a key forum for exchange. Beyond technical skill training, students highly valued the opportunities for soft skill training, such as scientific communication, which enhanced their adaptability and career readiness.

Challenges identified included the difficulties maintaining work-study-life balance, administrative hurdles associated with study abroad, the need for more professional skills training, and a desire for longer-term mentorship. Postdoctoral support and career development opportunities were also highlighted as areas for further support.

### End-of-programme review

The lessons learned report developed towards the end of the programme reinforced students’ mid-project feedback. Reflective discussions among PAMAfrica programme leaders identified several areas for improvement, including stronger administrative coordination between institutions, more structured student support and mentorship, and better monitoring of student progress. Other priorities included greater flexibility in training opportunities, stronger support for career development, and closer engagement with institutional leaders.

Due to delays in the launch of some of PAMAfrica’s research activities, partly due to the COVID-19 pandemic and partly because an additional partner (Merck KGaA, Germany) joined the consortium midway through the grant period, several master’s and PhD projects were not directly linked to PAMAfrica’s clinical studies. Although this was of concern to the funders of the programme, it allowed the master’s and PhD students to begin their studies without a major delay. Moreover, they continued to work in areas related to PAMAfrica’s focus and developed generic research skills and experience in infectious diseases.

Participation by **gender** was monitored and reviewed across training activities. It fluctuated through the course of the programme: women represented 25% of participants in 2023 and 46% in 2025. Overall, around a third of participants were women.

### Post-programme surveys

#### Students

The student survey was completed by 12 students, nine male and three female (response rate 80.0%). Five respondents were master’s students and seven were PhD students. Ten respondents were associated with PAMAfrica and two with SINDOFO. A third of respondents had completed their PhD or master’s and two-thirds were on track to complete; none had dropped out.

No respondents reported moving outside sub-Saharan Africa, while those who had moved institutions were still working in infectious disease. Less positively, three respondents (25%) reported that they were **not in paid employment:** two master’s graduates and one PhD student still completing their studies.

All respondents reported gaining **new knowledge** and, in most cases, have been able to apply this knowledge in their work (Figure 1). Respondents reported high levels of technical/practical **skills development** and have been mostly able to apply these skills. Students also reported learning other useful workplace skills and, to a lesser degree, being able to apply these skills.

**Figure 1:**
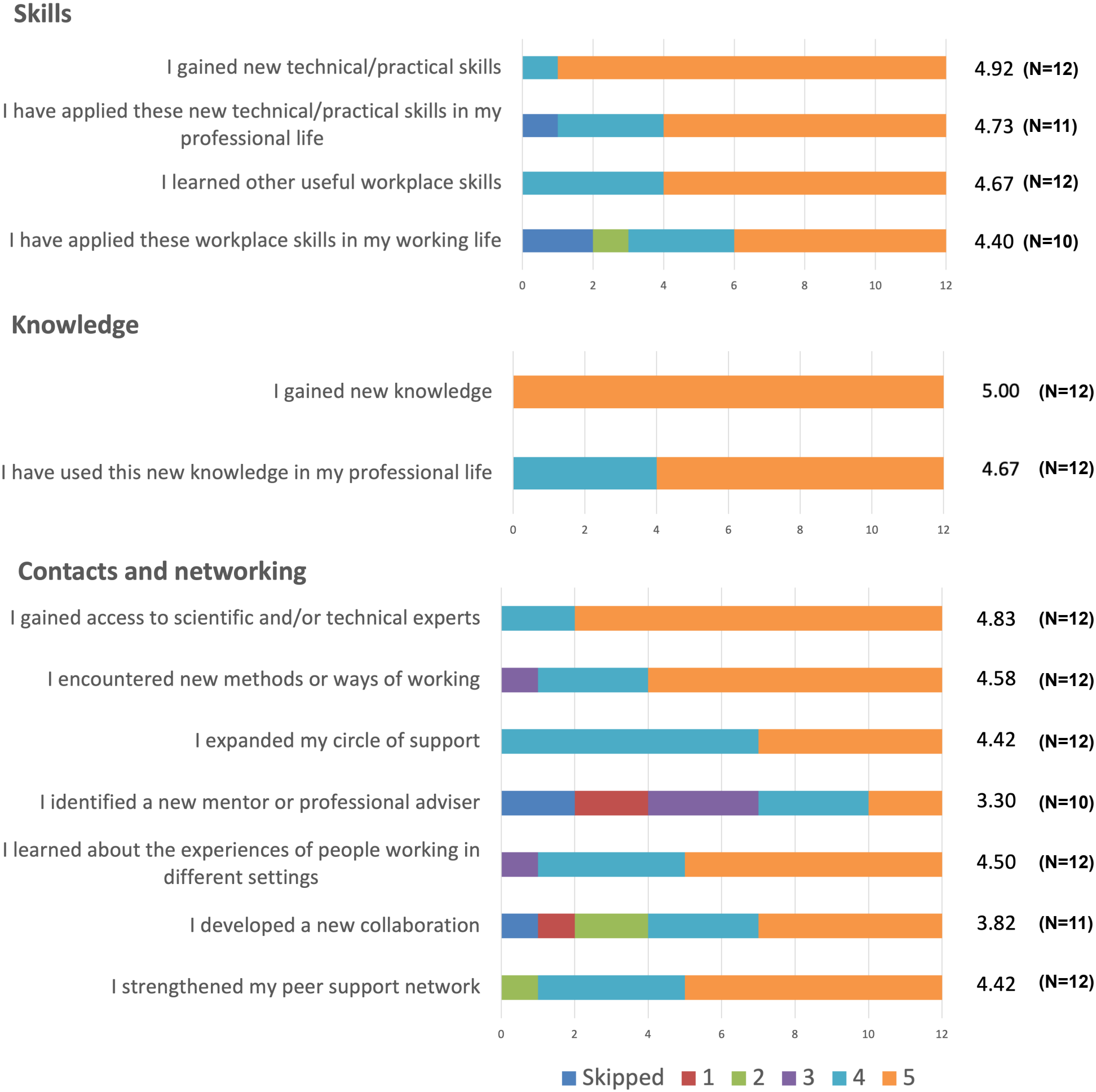
Students’ perceptions of impacts on skills, knowledge, and contacts and networks, based on end-of-programme survey.

Open-ended questions identified development of **statistical skills** (the focus of master’s training) as particularly beneficial. Respondents also highlighted how they had benefited from the development of other **transferrable skills**. Typically, respondents described the development of a **range of skills** during their PhD/master’s programme (quote M01, supplementary material). Newly acquired skills and expertise had also enabled some respondents to **provide technical and scientific support** at various projects at their local institution beyond PAMAfrica (quote M06).

Most respondents reported high impact on multiple aspects of **personal growth and development** (Figure 2; quote M02). The highest average scores were recorded for openness to new ways of doing things (4.83 out of 5) and confidence in the workplace (4.82). The lowest average score was for taking on a leadership role (4.55), although half of respondents gave the highest response (5).

**Figure 2:**
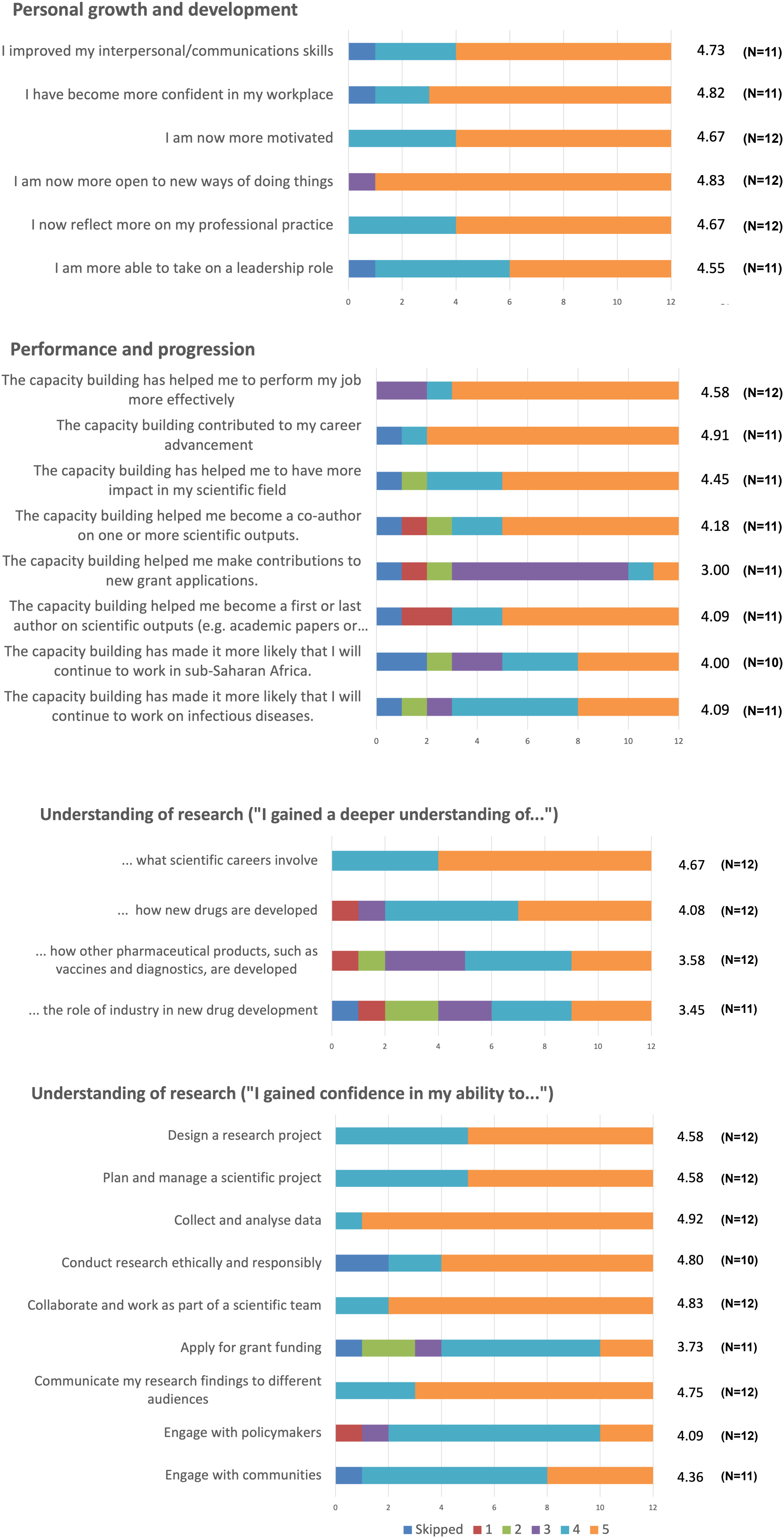
Students’ perceptions of impacts on personal growth and development, performance and career progression, and understanding of research, based on end-of-programme survey.

Respondents felt strongly that their master’s/PhD study had contributed to their **career advancement** (Figure 2; quote M03). There was also strong agreement that participation in the PAMAfrica programme had enabled them to **perform their job more effectively**. Less impact was seen on contributions to new grant applications, likely a reflection of their early-career status. High scores were reported for increased likelihood of continuing to work in sub-Saharan Africa (4.00) and on infectious diseases (4.09). Specific progress highlighted included a master’s student who had begun a PhD (quote M04) and another who had taken on greater responsibility (quote M05).

Respondents highlighted multiple positive aspects of **networking**, particularly gaining access to scientific/technical experts and encountering new methods or ways of working (Figure 1; quote P01). A lower average score was seen for development of new collaborations (3.82), likely a reflection of the relatively early stage of respondents’ careers. Some respondents had been able to identify a mentor or professional adviser, but this question elicited the lowest average score in this section (3.30).

The students survey also explored **scientific visibility, productivity and influence**. Capacity strengthening was felt to have had significant impact on becoming a coauthor on scientific publications (4.18; quote P02) and senior authorship (4.09).

Respondents gained a good understanding of **scientific careers** through their PhD/master’s studies (Figure 2). Most (but not all) had gained a good understanding of how new drugs are developed. Less impact was seen on students’ understanding of how other pharmaceutical products are developed and the role of industry in new drug development.

In terms of different types of **research activities**, respondents generally reported strongly positive impacts, particularly on the ability to collect and analyse data (4.92), collaborate and work as part of a scientific team (4.83), and conduct research ethically and responsibly (4.80; Figure 2).

Individual capacity-strengthening can have wider benefits by enabling **diffusion of knowledge and skills** from those being trained to colleagues. Most respondents had been able to pass on new scientific knowledge or skills to colleagues (supplementary Figure S1; quote M07). Most shared with two to four colleagues, while a few reported engaging with more than 10 colleagues (supplementary Figure S2). Pathways of knowledge diffusion can follow both formal (training sessions) and informal (ad hoc advice), which are important mechanisms for strengthening wider **institutional capacity**.

#### Trainees

A total of 41 responses were received, including one duplicate, which was excluded (40 unique responses; 10.3% response rate, lower than for students). Of the 37 respondents who reported their gender, 24 (64.9%) were male and 13 (35.1%) were female. Eight respondents provided no quantitative feedback, so quantitative analyses were based on a maximum denominator of 32. The time since course completion varied from within the past twelve months to more than two years.

Most respondents (29 out of 32) reported remaining at the same institution. One out of 32 respondents reported that they were no longer working in sub-Saharan Africa and one respondent reported not being in paid employment. The findings suggest that retention was high among respondents, although trainees who had left their institutions may have been less likely to respond.

Respondents reported high levels of **new knowledge and skill acquisition** and in most cases had been able to apply them in their professional lives (Figure 3). Some contributors pointed to other useful skills they had picked up and applied in their workplaces (quote T01).

**Figure 3:**
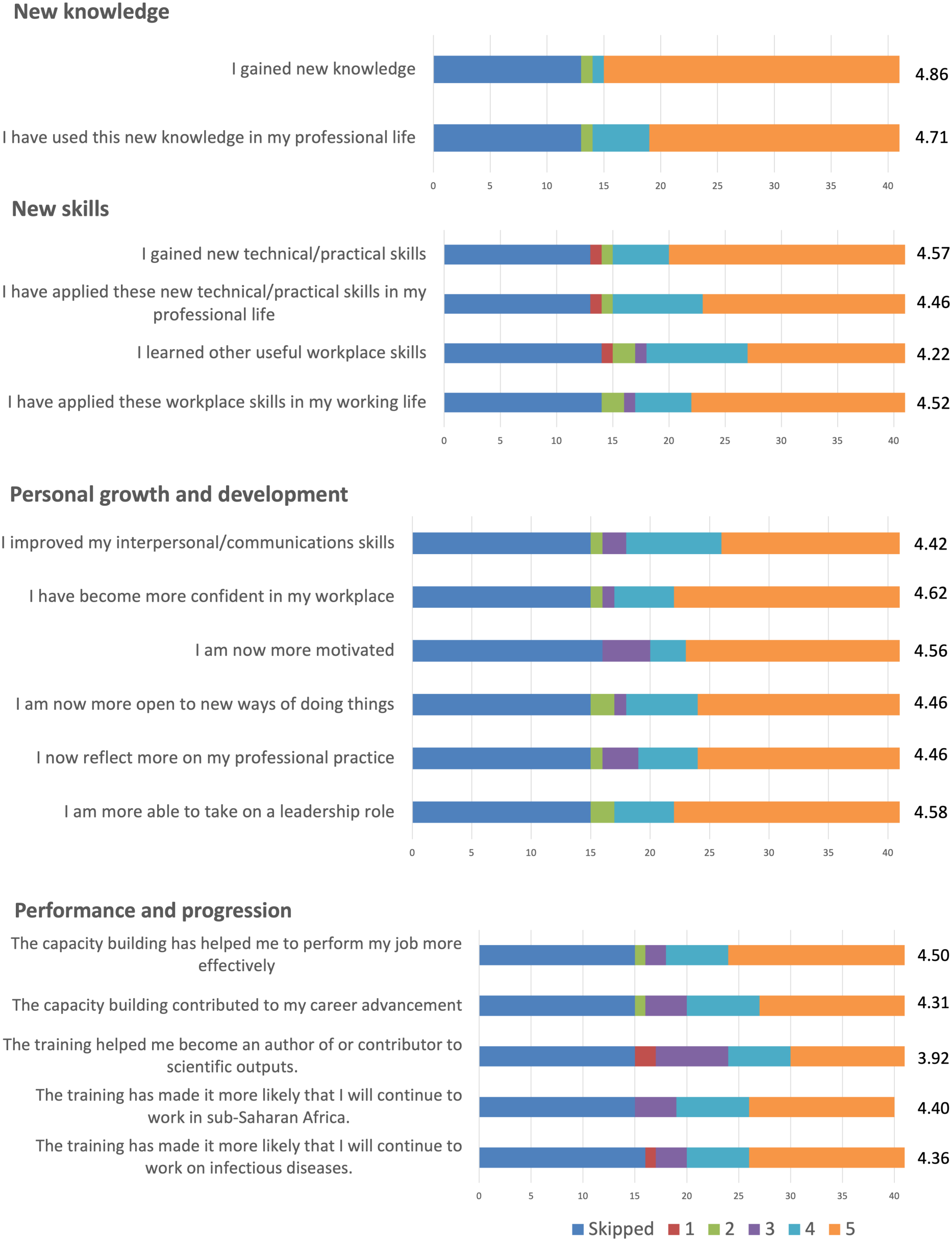
Trainees’ perceptions of impacts on knowledge, skills, personal growth and development, and performance and career progression, based on end-of-programme survey.

Respondents were generally positive about most aspects of impacts on **personal growth and development** (Figure 3). Strongly positive effects were seen for confidence (4.62), motivation (4.56) and leadership (4.58). These factors were seen as important to trainees’ capacity to expand their contributions to research activities (quote T02).

Respondents mostly agreed that training had enabled them to **perform their job more effectively** and had contributed to their **career advancement** (Figure 3). Most also reported that it had made them more likely to continue working in sub-Saharan Africa and on infectious disease.

In terms of contacts and networking, the highest impact was seen for **access to scientific and/or technical experts** and encountering **new ways of working** (Figure 3; quote T03). Trainees had less opportunity for networking than students, but several reported that they had been able to **expand their circle of support** or identify a new **mentor or adviser** (quote T04). Beyond specific training activities, some respondents also described the wider benefits of being part of a **multi-country consortium** (quote T05).

Training activities were felt to have had less impact on **scientific outputs**, not unexpectedly given the short-term nature. Nevertheless, significant numbers reported that training had enabled them to contribute to scientific outputs (quote T06).

Most respondents reported **passing on knowledge/skills to colleagues**, and nearly 40% reported sharing with more than 10 colleagues (supplementary Figure S2).

#### Institutions

Three out of six institutional leaders provided responses. Respondents described PAMAfrica’s capacity-strengthening activities as critical to their institutions’ effective participation in the project (supplementary Figure S3) and reported that these activities contributed substantially to overall institutional capacity.

Clinical research management and the ability to safeguard study participants were rated as the areas of greatest improvement (supplementary Figure S4). Overall, the survey indicated strengthening in nine of the 13 areas assessed. All three respondents reported that capacity strengthening improved **adherence to GCP/GCLP standards**. Two leads reported that capacity strengthening improved laboratory diagnostic capacities and helped to achieve GCP certification.

All three respondents perceived that PAMAfrica’s capacity strengthening activities had contributed to their institutions’ ability to make **greater contributions to other projects** that they were working on, **participate in additional projects** and **attract additional funding**, indicating that PAMAfrica’s capacity-strengthening benefits extended beyond the project itself (supplementary Figure S5; quote L01).

Two out of three respondents reported strong impacts on **development of new collaborations** and being able to take on a **leadership role** in wider research studies. Two out of three respondents reported impact in other areas, including enhanced quality of postgraduate training, enhanced ability to engage with industry or other stakeholders, and increased scientific productivity.

All reported that they had been able to **sustain enhanced institutional capacities** after the project. Individual institutions reported challenges in sustaining enhanced institutional capacities in five out of 13 specific areas (supplementary Figure S6). Factors identified as supporting sustainability included public or philanthropic funding, advance planning and flexible use of existing funds (supplementary Figure S7). Barriers included limited financial support, fewer funding opportunities and difficulty retaining staff (supplementary Figure S8).

Respondents highlighted two priorities for sustaining research capacity: continued support for students and trainees to help them remain in employment and develop professionally (quote L02), and investment in research infrastructure (quote L03). One respondent noted that limited funding for infrastructure made it harder for institutions to host studies, attract further funding and grow to a sustainable size (quote L04). Investing in core research infrastructure aligned with institutional priorities was recommended, enabling shared facilities to support multiple studies and long-term sustainability (quote L05).

## DISCUSSION

Overall, the evaluation suggests that PAMAfrica’s capacity-strengthening activities were valued by participants, with perceived benefits extending beyond knowledge and skills to confidence, professional networks and career development. Reported application and sharing of learning suggest potential benefits beyond those directly trained. Institutional leaders also perceived contributions to participation in other studies and access to funding. These findings illustrate possible pathways from individual training to institutional capacity and potential long-term outcomes of the programme.

### Strengths and limitations

A key strength of this evaluation is its grounding in a real-world malaria research programme, generating practical lessons for capacity-strengthening design, implementation and evaluation. It adds to the limited literature on research capacity strengthening in malaria, with insights relevant to other disease areas, particularly within multi-country collaborative research programmes.

Several limitations should be considered. The small institutional sample and low trainee response rate limit the representativeness of the findings. As participation was voluntary, respondents may have been more likely to provide positive responses. As the evaluation relied on self-reported perceptions without baseline or comparison data, it is difficult to attribute reported outcomes directly to PAMAfrica’s activities. Several members of the evaluation team were directly involved in the PAMAfrica programme. While their familiarity with the programme provided valuable contextual knowledge, this involvement may also have influenced the evaluation design and result interpretation. The findings should therefore be interpreted as exploratory evidence of perceived outcomes rather than definitive measures of programme impact.

### Short-term evaluation and implications for future initiatives

The short-term evaluation of individual training courses was significantly influenced by the enforced shift to online delivery due to the COVID-19 pandemic. On one hand, there was loss of direct contact between tutors and learners, and between peers. On the other hand, virtual delivery reduced costs and facilitated participation in training activities, including among those who would have had difficulty travelling.

The capacity-strengthening workstream was led by a subgroup within the Consortium but would have benefited from greater involvement of all participating institutions. Stronger involvement of Principal Investigators or institutional leaders could help strengthen alignment with institutional priorities and encourage stronger participant commitment.

A mix of project-specific technical training and general development of research competencies was included in the programme. The latter is shared across global health programmes, and there is scope to reduce duplication of efforts through the development of **standardised, open-access resources** that can be adapted locally. For its part, PAMAfrica worked with the related SINDOFO programme to minimise duplication of efforts. For future initiatives, funders should encourage the use of existing and shared training resources and consider working with experienced partners to adapt and expand these resources.

The **gender** distribution in the programme was in line with the regional make-up of the scientific workforce^15^. Nevertheless, more efforts could have been made to understand and mitigate potential gender-related barriers to participation and to ensure equitable participation, for example by setting annual targets.

**In terms of studentship,** planning should begin early in the programme. Clinical trial logistics are complex, and commercially sponsored trials present data confidentiality challenges, which requires careful consideration of how students can be integrated into programme activities. Stronger and earlier engagement with institutional administrators could have avoided or minimised the administrative challenges. In addition, short-term exchanges/placements could be considered as a beneficial alternative approach, building on the well-established institutional connections, including with industry partners. Rotational placements within different types of institutions could offer broader exposure to diverse professional settings.

A more structured support for maintaining **work-study-life balance** could be considered. Additional resources for mental health support and time management would be beneficial, and specific mechanisms should be considered for students navigating major life events, such as pregnancy and parenting, to promote equity, inclusion and academic continuity. A gender-sensitive approach should be taken to understand and address issues that may affect women particularly.

Future initiatives should also consider additional support on career planning and progression, as well as formalised mentorship frameworks. Partner institutions should be encouraged to commit to supporting students beyond their academic training, including integration into ongoing research projects or institutional roles. Creating stronger peer support groups would also foster experience sharing and mutual learning. Sustained career pathways, however, require system-wide support beyond individual projects.

### Post-programme survey on long-term outcomes

The student and trainee surveys provided further evidence that PAMAfrica’s capacity-strengthening activities had mostly been **highly valued** by participants. The results point to a **wide range of positive impacts** on knowledge and skills, personal growth and development, contacts and networking, and workplace performance and career development. Although it is relatively soon to be drawing conclusions, the feedback is consistent with an increased likelihood that students and trainees will continue to work in sub-Saharan Africa and on infectious diseases.

The findings also emphasise that the impacts of **capacity strengthening extend beyond acquisition of new knowledge and skills**. The breadth of the surveys enabled impacts to be detected in personal traits such as confidence and motivation, and on other aspects that will support participants in their academic careers, such as strengthening of networks. The surveys also illustrate the potential of individual training activities to have a multiplier effect, with the diffusion of knowledge and skills to colleagues, contributing to build institutional capacity.

The feedback from institutional leaders is notable in providing evidence that individual capacity strengthening contributed to important downstream institutional-level impacts, such as participation in additional studies and securing additional funding. Caution is warranted to attribution, as some downstream impacts, such as enhanced local credibility with policymakers, may also be related to participation in an international consortium in addition or instead of the capacity strengthening activities per se.

**Infrastructure support** was available through the PAMAfrica programme but only for equipment essential for clinical trial conduct, which was a constraint highlighted in the institutional survey. In general, institutional leaders noted the difficulty in raising funds for substantial infrastructure development. Long-term investment can be particularly beneficial, including the development of platforms able to support multiple studies. EDCTP and other funders could consider how best to balance project-essential capacity strengthening with broader investment in research capabilities and African scientific leadership to enhance sustainability and long-term impact.

### Interpreting findings alongside other capacity-strengthening evaluations

To contextualise our findings, we examined the evaluation approach alongside those used in other global health programmes. Although evaluations are routine, evaluative practice differs widely. Evaluation of training tends to take a short-term perspective, seeking to identify participants’ opinion of a course and immediate outcomes, which can be a valuable way to optimise course design and delivery. By its nature, however, capacity strengthening requires a longer-term perspective.

Other global health programmes have used a diverse range of approaches to assess short-term results (Table 2). Commonly, mixed methods approaches have been used, with qualitative feedback obtained through open-ended surveys or semi-structured interviews. Some programmes have gone beyond single-timepoint feedback to track changes in knowledge and other individual outcomes through pre- and post-training or ongoing assessments.

**Table 2:** Approaches taken to evaluate capacity-strengthening activities in global health projects and programmes.

| **Project** | **Project focus** | **Approach adopted** |
|---|---|---|
| **EDCTP-funded projects** |  |  |
| GELA | Strengthening the capacity of clinical guideline developers in sub-Saharan Africa | Comprehensive formative approach to evaluation<sup>19</sup>, encompassing a two-stage survey process to track learning outcomes, with semi-structured participant interviews and structured project team reflections<sup>20</sup>. |
| INTENSE-TBM | Evaluating an intensified treatment for tuberculous meningitis | Evaluation focused on ensuring that sites in four sub-Saharan African countries had the clinical and laboratory capacity to participate, alongside training in GCP/GCLP and infection prevention and control (IPC)<sup>21</sup>. |
| FreeBILy | Diagnostic development for schistosomiasis control | Project evaluation included a mixed methods analysis of adherence to GCP during its main clinical trial, identifying a range of factors associated with protocol deviations<sup>22</sup>. The authors note the importance of training to build GCP capacity, but also suggest that clinical trial monitoring needs to move beyond simple tracking of numbers to monitor how well GCP standards are adhered to in practice and to inform regular training cycles. Linking clinical trial monitoring to individual capacity strengthening could support more systematic assessment of GCP capabilities and inform ongoing refresher training. |
| PROFORMA | Developing pharmacovigilance capacity in four East African countries | The project evaluated the use of short-term training courses to build capacity<sup>23</sup>. It also sought to assess impacts on pharmacovigilance reporting<sup>24</sup>, while acknowledging that attribution of changes observed to PROFORMA is challenging, for example because of other concurrent training activities. |
| WANETAM (West Africa Network of Excellence for TB, AIDS and Malaria) | A clinical trial network that has conducted extensive training activities (short term and master’s/PhD and postdoctoral) and infrastructure capacity strengthening | WANETAM has reported impacts at the institutional level, leveraging the Stepwise Laboratory Improvement Process Toward Accreditation (SLIPTA) framework developed by WHO’s Regional Office for Africa, to assess development of laboratory capacities over time<sup>25</sup>. |
| **Other projects and programmes** |  |  |
| INTREC | Research into the social determinants of health | Mixed methods approaches have been used to gain feedback from participants, with qualitative feedback obtained through open-ended survey questions or semi-structured interviews<sup>26</sup>. |
| Clinical epidemiology master’s programmes | Strengthening clinical epidemiology research capacity in Africa | Evaluation across five training programmes, including participant surveys exploring perceptions of training and career impacts<sup>27</sup>. |
| ClinOps | Clinical trial operations training programme in Africa | Quantitative pre- and post-surveys (measuring changes in trainees' confidence in clinical trial domains and leadership and coordination skills) and qualitative end-course evaluations gathering feedback on the course content, organisation, technology and instructional methods<sup>28</sup>. |
| Center for International Reproductive Health Training at the University of Michigan | Sexual and reproductive health research capacity in sub-Saharan Africa | The evaluation was based on Social Cognitive Career Theory and used the CRAI framework to track development of confidence in different aspects of clinical research<sup>29</sup>. |
| Qualitative Research Leaders (QRL) programme | Qualitative research capacity in LMICs | Mixed methods approach with periodic participant surveys, pre/post surveys to assess changes in knowledge and skills, and a one-year post-programme series of in-depth interviews and survey of productivity<sup>30</sup>. |
| Makerere University/ University of California, Berkeley Biosciences Training Program | Hands-on laboratory workshop initiative for students from Makerere University, Uganda | Post-course survey of participants one-year follow up survey, and in-depth interviews to explore impacts on participants’ skills, confidence and interest in research, and their subsequent research involvement<sup>31</sup>. |
| University of the Witwatersrand MSc programme with implementation science specialisation (co-developed with University of North Carolina) | Implementation science capacity-strengthening in South Africa | Participant surveys both one year and five years post-graduation, to assess longer-term impacts on career development<sup>32</sup>. |
| Canadian Institute for Health Research (CIHR) HIV international postdoctoral fellowship scheme | Strengthening HIV research capacity in LMICs | Ongoing monitoring of fellows’ scientific productivity, networking, workshop presentations and post-fellowship grants<sup>33</sup>. |
| Next Generation Scientist program | A multi-partner public–private partnership building capacity at master’s, PhD and postdoctoral levels in LMICs | An analysis of spontaneous feedback from fellows supported over a 7-year period, publication records, discussion at a global summit, and a survey of career progress and perceptions of impact of the NGS program on professional trajectory and achievements<sup>34</sup>. |
| HIV clinical pharmacology capacity-building programme | Partnership between University of Zimbabwe and the University at Buffalo State University of New York to strengthen HIV clinical pharmacology in Zimbabwe, for example through exchange visits | Assessment of scholarly outputs and their impact on policy, other scientific contributions, and successful grant applications<sup>35</sup>. |
| PRECISE | Capacity-strengthening network for maternal and child health research in sub-Saharan Africa | The project considered impacts within a theory of change framework, but with limited detail of how progress along a pathway to impact could be measured<sup>36</sup>. |
| TDR | Clinical Research and Development Fellowship (CRDF) initiative (1999–2021) | The evaluation adopted a bibliometric approach: Using a pre-/post-fellowship comparison, it found that the median number of publications, senior authorship, impact factor of journals and North–South collaborations all increased, pointing to an impact on productivity, research quality and collaborations<sup>37</sup>. |

Attempts have also been made to understand longer-term impacts. Surveys or interviews have been used to obtain participant feedback at the end of programmes and a year or more later. For researcher-based capacity strengthening, longer-term evaluations have often focused on scientific productivity, generally publication of academic papers.

Like other evaluation, we combined quantitative and qualitative feedback but looked beyond learning outcomes and scientific productivity to explore knowledge sharing, personal development and perceived institutional benefits. This offers practical insights into how individual training may contribute to institutional capacity, while highlighting the difficulty of attributing longer-term outcomes to specific activities, and offered basis for future evaluation framework refinement. Box 1 summarises some of the challenges in choosing indicators, methods and timing and interpreting results.

Further efforts are needed to develop a more systematic approach. Box 2 outlines some practical considerations for funders and implementers, including embedding multi-stage evaluation within programme monitoring, using shared competency and institutional assessment frameworks, and planning follow-up beyond grant completion to assess sustainability.

## Conclusion

Capacity strengthening is core to many global health funders’ strategies and aligns with global health priorities, including greater health sovereignty as envisaged in ‘The Accra Reset’, which calls for regionally led research, clinical trials and scientific capability aligned with national and regional priorities^16^. Despite substantial investments, understanding its longer-term outcomes, particularly at the institutional level, remains challenging.

This evaluation of PAMAfrica’s capacity-strengthening activities found evidence of perceived benefits at both individual and institutional levels, at several points along a pathway to impact aligned with EDCTP’s theory of change and potentially those of other global health funders. Drawing on this experience, we identified opportunities to enhance future capacity-strengthening activities and lessons for programme design, while highlighting the need for more systematic and standardised approaches to monitoring and evaluating their longer-term impact.

## Data Availability

Full data can be obtained by request from the corresponding author.

## Acknowledgements

The authors would like to thank all PAMAfrica consortium partners and collaborators for their valuable contributions, commitment and collaboration throughout the programme, particularly in supporting the design and delivery of capacity-strengthening activities. We are also grateful to all master’s and PhD students, training participants and institutional leaders who shared their experiences, feedback and reflections, both during and after the programme.

## Contributor statement

YL and IJ contributed equally to the conceptualisation of the evaluation and led the analysis and drafting of the manuscript. YL coordinated the evaluations conducted during the PAMAfrica programme, led the development of the lessons-learned report, and administered the post-programme surveys. IJ led the design of the post-programme evaluation, developed the survey instruments, and conducted the data analysis. EM and HD co-led PAMAfrica’s capacity-strengthening workstream, providing programme oversight and strategic direction, and contributed to the conceptualisation of the evaluation and interpretation of findings. NC, TN and MB-D contributed to the conceptualisation of the evaluation and development of the survey instruments. EM, HD, NC, TN and MB-D provided critical review and input to the manuscript. All authors reviewed and approved the final manuscript. **Use of artificial intelligence:** Microsoft Copilot was used to support editorial review and language refinement during manuscript preparation. Its use was limited to writing and editorial assistance rather than research data analysis. All AI-assisted suggestions were reviewed and revised by the authors, who take full responsibility for the final manuscript and its content.

## Availability of data

Full data can be obtained by request from the corresponding author.

## Ethical approval

The post-programme evaluation involved surveys of students, trainees and institutional leaders to gather feedback on their experiences and perceived outcomes of capacity-strengthening activities. The evaluation was considered low risk by the project team, and formal ethical approval was not sought. Participants were informed of the purpose of the evaluation before completing the surveys and provided consent for their responses to be used in project outputs and publications, including the use of anonymised quotations.

### Box 1: Key evaluation challenges

- **What should be measured**? Outputs (e.g. numbers trained) are the easiest to measure, while factors such as knowledge, skills and confidence can be tracked prospectively or retrospectively. Longer-term impacts, while potentially more significant, are harder to assess and attribute to specific interventions and may emerge well after a project ends.
- **How should they be measured**? Quantitative, qualitative and mixed-methods approaches are widely used, and each have their own advantages and disadvantages. Quantitative measures offer more scope for statistical analyses, longitudinal and comparative studies, while qualitative studies can provide added depth and nuance. Tests and quizzes can provide more objective data but are limited in what they assess, as training is not just about knowledge gain, and knowledge gain does not necessarily translate to practice.
- **When should they be measured**? Post-event or programme-end evaluations are most common and convenient. Mid-programme and mid-series evaluations can be used to refine approaches in light of participant feedback. However, they provide limited insights into key issues such as application of new knowledge and skills or longer-term impacts. Later follow-up with participants can close some of these gaps, but this approach can be challenging for programmes of defined duration. Longer follow-up allows more time for downstream impacts to emerge, but increases the influence of external factors, complicates attribution and limits opportunities to inform ongoing programme design.
- **How should results be interpreted**? It is very rare for an evaluation to conclude an intervention has been ineffective. Nearly all can point to some change and make the case that the intervention has been successful. Formative evaluations may pre-specify targets, although there is generally little evidence on which to base these targets. In large part, this reflects the fact that there is no consensus approach on the ‘how, what and when’ of evaluation, a key obstacle to comparative studies. Although there is a diversity of different types of capacity strengthening with different objectives, development of more standardised approaches could help to promote more rigour in evaluations and facilitate comparisons, generating evidence to quantify impact and to underpin refinement of best practice.

### Box 2: Lessons learned for evaluation of capacity strengthening

Possible implementable options to encourage more standardised and informative approaches to the evaluation of research capacity-strengthening activities.

1. At the activity level, projects could consider **multi-stage evaluations** that combine baseline assessments, short-term post-activity evaluations, and follow up after a set period (e.g. one year).
2. Funders and grant-holders could ensure that a **wider set of outcome measures** are assessed to track impacts beyond knowledge and skills acquisition.
3. Grant-holders could make efforts to integrate training with a wider **project monitoring and evaluation** framework, so that competency development plans are closely linked to project needs.
4. Funders could work with the research community on the development of **standardised metrics** so that there is more scope to compare outcomes across activities.
5. Funders could consider developing **competency frameworks** specific for global health capacity-strengthening initiatives, to provide a framework for the design of capacity-strengthening programmes and evaluation instruments; these could build on existing frameworks, such as one for research managers^17^.
6. Grant-holders could focus on **formative evaluation** and ongoing development of individual competencies, to facilitate more personalised evaluations and course corrections during master’s/PhD programmes.
7. Grant-holders could also consider incorporating **mental health/welfare assessments** into monitoring activities.
8. Funders and institutional leads could consider adopting a standardised approach to **institutional capacity assessment**, along the lines of ‘maturity levels’ used to assess competency development in other domains (e.g. regulatory systems). This could be used to track the development of institutional capacity over time and facilitate the development of strategic capacity-development plans by institutions. Existing frameworks such as SLIPTA (Stepwise Laboratory Improvement Process Towards Accreditation) could be incorporated into such frameworks.
9. Funders and other stakeholders should increase the focus on the **sustainability of individual and institutional capacity**. For the former, this could include efforts to enhance career progression pathways^18^ and retention within African systems. For the latter, a deeper understanding is needed of sustainability challenges and successful resilience activities to inform the activities of global health funders and national stakeholders.
10. Funders could consider how **strategic infrastructure funding** could be leveraged to enhance and sustain research capacity, alongside training schemes. The degree to which South–South networks have been able to develop institutional capacity could be assessed as a starting point.

## Footnotes

^1^EDCTP2 (2014–2026) was the second programme of the European & Developing Countries Clinical Trials Partnership, supported under the EU’s Horizon 2020 framework. Global Health EDCTP3, established in 2021 under Horizon Europe, is its successor programme. As EDCTP2 entered its final phase, Global Health EDCTP3 was also consulted during the development of the post-programme survey.

