## Supplementary material for "Assessing the impact of research capacity-strengthening: Lessons learned from PAMAfrica activities in sub-Saharan Africa"

### 1. Survey instrument development

Questions were collaboratively developed by a small project team from MMV, with additional input from representatives of EDCTP and PAMAfrica’s academic partners. Surveys were mostly based on Likert-style questions, with a statement-based format that survey recipients could respond to on a scale from 1 (disagree strongly) to 5 (agree strongly). Open-ended questions provided opportunities for respondents to provide more details, specific examples or reflections on their experiences.

After iterative review of drafts, surveys were developed in SurveyMonkey and piloted. The final surveys were sent by email to 15 master’s and PhD students (11 from PAMAfrica, four from SINDOFO), 390 trainees whose email addresses could be located and six institutional leaders. The survey was not made available beyond the target populations. Collecting contact emails for trainees was challenging as the programmes had not sought to maintain contact with all participants. Retrospective analysis suggested that 383 individuals in total had received training through PAMAfrica and SINDOFO. Email contacts were obtained for 411, but 28 did not reach their intended recipients.

The purpose of the survey was explained, and approval was sought for use of responses in research outputs (including unattributed quotes). Participation was voluntary and no incentives were offered. The survey was available between 7 and 21 September 2026.

Due to the use of Likert-style responses, answer options were not randomised. No adaptive questions were included. The surveys consisted of 88 items over seven pages (students), 61 items over seven pages (trainees), and 35 items over five pages (institutional leaders). No completeness checks were undertaken and respondents did not have an opportunity to review their responses. SurveyMonkey prevents respondents from submitting multiple responses. Nevertheless, a manual check for duplicate responses revealed one duplicate entry. The entry that was most complete was retained.

For quantitative questions, responses were reduced to a single dimension (average score out of 5, with the number of responses received for each question used as a denominator). As the survey was exploratory and not intended to be representative, no statistical corrections have been made. Representative quotes were selected by the lead analyst (IJ). Given the focused nature of questions, no formal coding or thematic analysis was conducted. Contributions included here have been minimally edited to correct spelling mistakes and confusing grammar. Responses in French were translated using Google Translate.

### 2. Additional figures

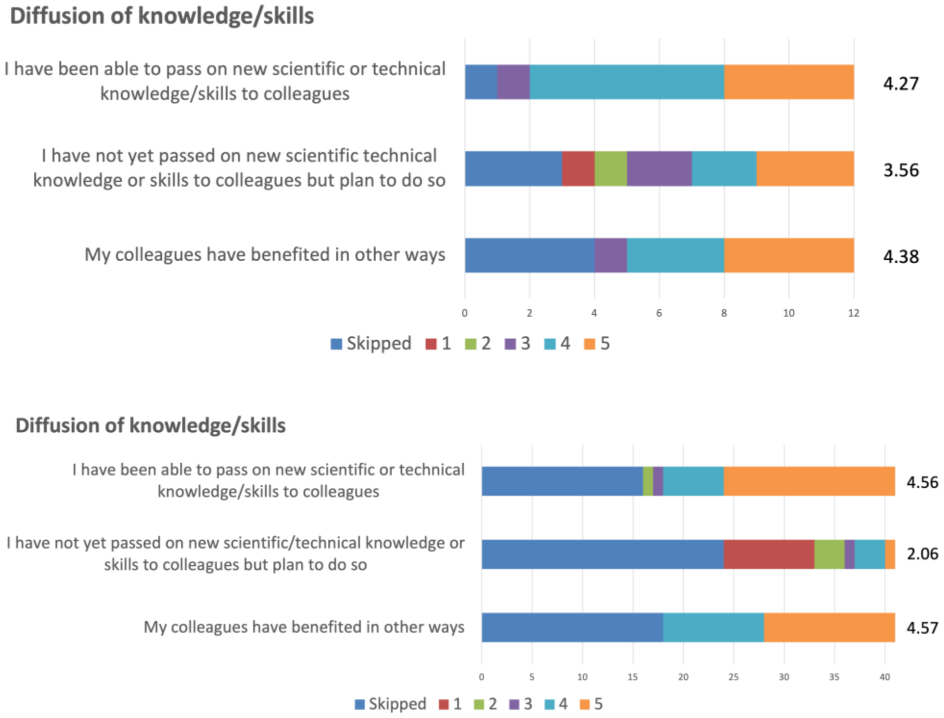

*Figure S1: Passing on of knowledge/skills to colleagues by students (top) and trainees (bottom).*

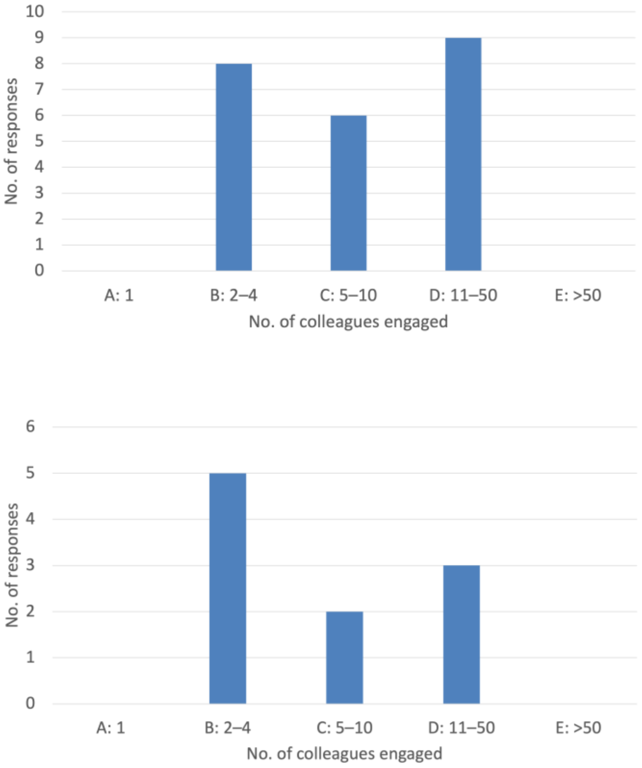

*Figure S2: Number of colleagues engaged by students (top) and trainees (bottom).*

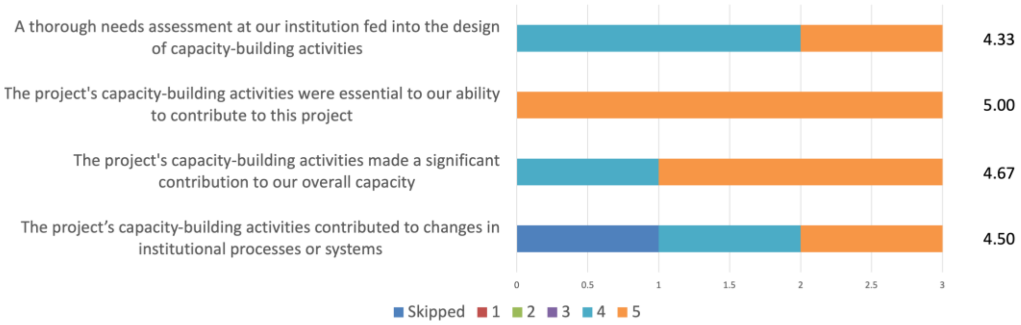

*Figure S3: Institutional leads’ views on the value of PAMAfrica capacity building (n = 3).*

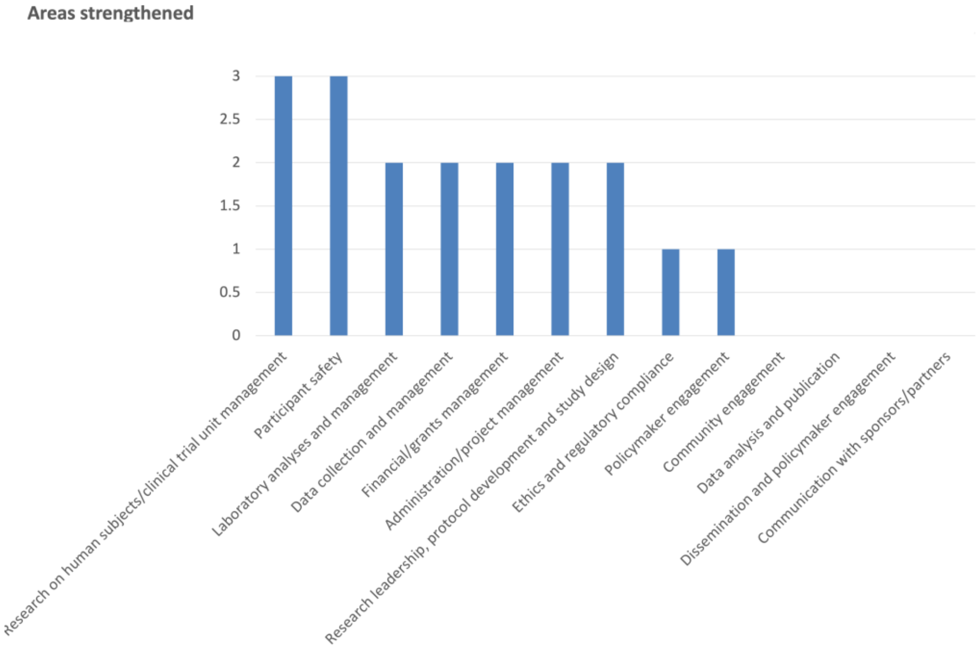

*Figure S4: Institutional leads’ views on areas strengthened by PAMAfrica capacity strengthening (n = 3).*

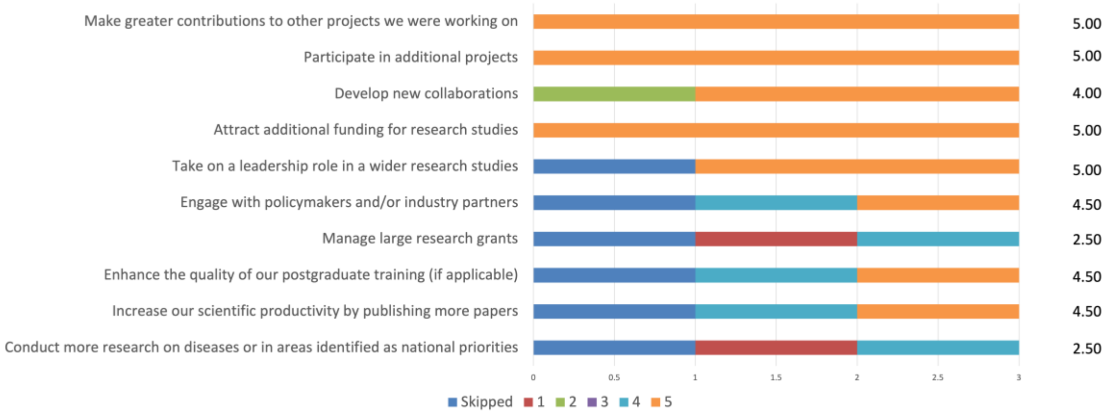

*Figure S5: Institutional leads’ views on institutional impacts of PAMAfrica capacity strengthening (n = 3).*

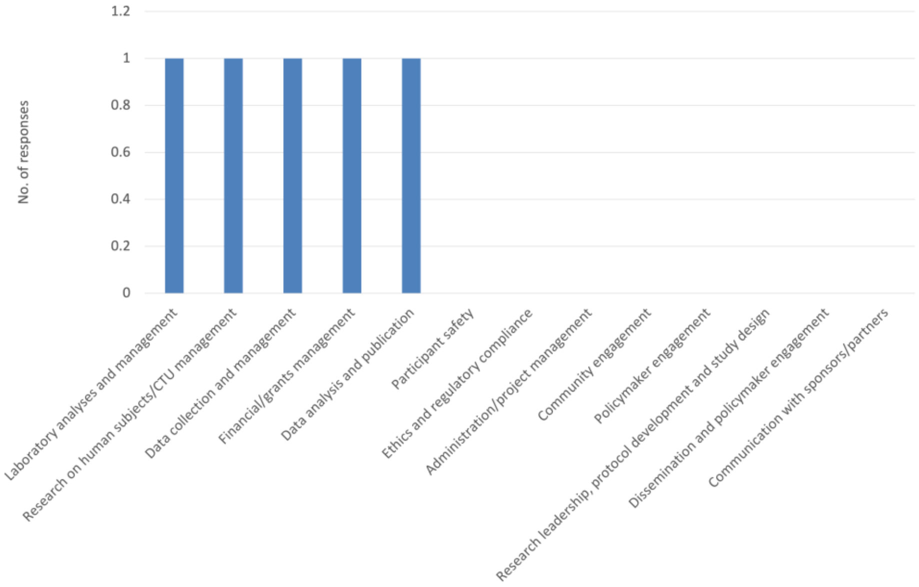

*Figure S6: Areas where sustaining capacity has been challenging (n = 3).*

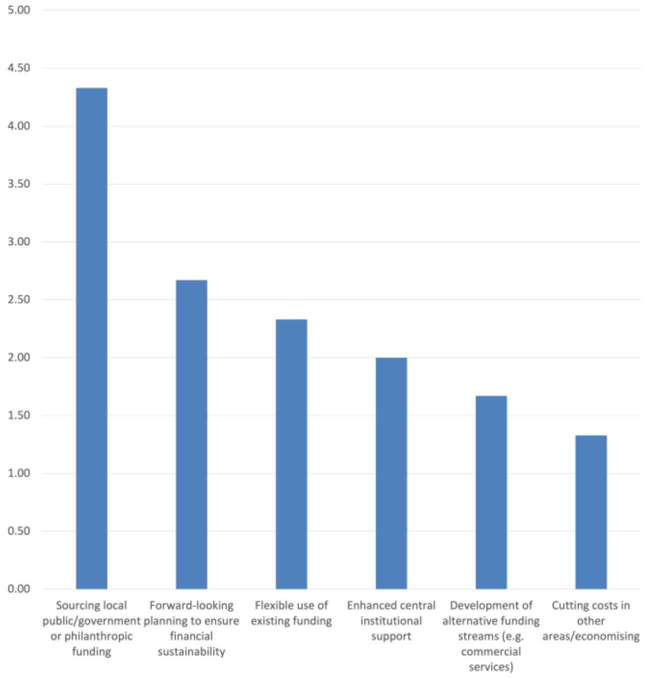

*Figure S7: Most significant enabling factors, based on scoring according to size of contribution (n = 3).*

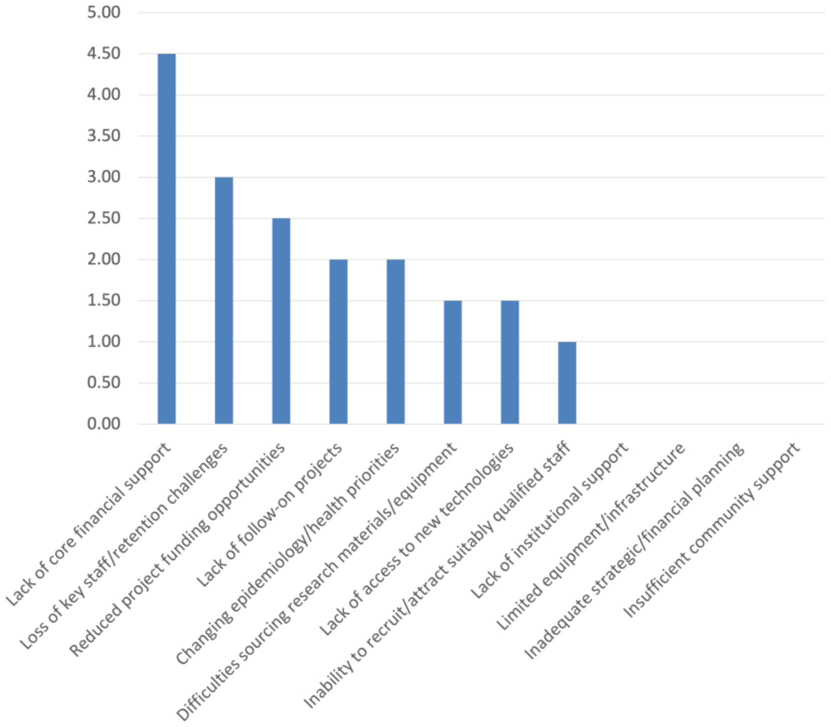

*Figure S8: Most significant obstacles, based on scoring according to size of contribution (n = 3).*

### 3. Selected quotes from survey respondents

## M01

*In my role as trainee, I applied skills: epidemiology thinking, data management, statistical analysis in Stata and R, protocol and report writing to my team. Alongside this, I relied on coordination with field teams, supervision of data collectors, communicating results to non-statisticians, working in French and English. **Together these skills allow me to move a study from raw field data to interpretable results that programme staff can act on.***

*M, master’s, South Africa/Burkina Faso*

## M02

*These challenges have concrete effects on my professional identity, **helping me evolve from a student into a practitioner and educator**. As a result, I now possess the troubleshooting grit and leadership skills needed to translate dense data into public health impact,*

*M, master’s, South Africa/Burkina Faso*

## M03

*The capacity building has helped me perform my job more effectively by **strengthening both my technical and practical skills**. I am now better able to plan and analyse research studies, select appropriate statistical methods, use different statistical tools, and communicate results more clearly to research collaborators. It has also improved my confidence in handling more complex analytical tasks and contributing to multidisciplinary research projects*

*M, master’s, South Africa*

## M04

*It also supported my progression toward greater involvement in clinical research and statistical methodology and **created opportunities for me to pursue a PhD**, which is further strengthening my scientific collaborations and supporting my continued professional development.*

*M, master’s, South Africa*

## M05

*Capacity-building activities have contributed significantly to my career advancement by strengthening my expertise in epidemiology, biostatistics, data management, and clinical research. **The knowledge and skills gained have enabled me to take on broader responsibilities**, including working as a Data Manager, Data Analyst, and Biostatistician on [an additional] project.*

*M, master’s, Burkina Faso*

## M06

*The skills acquired in epidemiology, biostatistics, data management, and statistical analysis have enabled me to **provide technical and scientific support to several research projects at [my institution]**. These experiences have **increased my visibility and contribution within multidisciplinary research teams** and have strengthened my ability to provide scientific and technical input to research activities.*

*M, master’s, Burkina Faso*

## M07

*I have actively shared my skills by **organizing an epidemiology and statistics consulting** for my peers, where I develop and share statistical tutorials. Additionally, **I provide ongoing methodological support to colleagues**, advising on modelling and study design which has directly enhanced the analytical rigor and efficiency of their own research projects*

*M, master’s, South Africa/Burkina Faso*

## P01

*I had the opportunity to share experiences and gain valuable insights into research implementation and project management across different African countries. **Working with colleagues from diverse backgrounds allowed me to learn from their challenges, expertise, and approaches to problem-solving**.*

*F, PhD, Mozambique*

## P02

*Through the capacity-building programme, **I published 4 peer-reviewed articles**. The capacity-building programme strengthened my scientific impact by supporting the publication of four peer-reviewed articles and increasing my H-index from 5 to 7. **These achievements have enhanced my scientific visibility and recognition within my research field**.*

*M, PhD, Germany*

## T01

*These skills have helped me to **organise my work, manage my time, and pay more attention to details**. Overall, the training has made me more confident and careful in my work and has helped me contribute better to the quality of our research activities.*

*F, research laboratory scientist, Rwanda*

## T02

*The training has helped me grow both personally and professionally in my laboratory research work. **I have become more confident in carrying out my responsibilities, communicating with colleagues, and sharing my ideas**.*

*F, research laboratory scientist, Rwanda*

## T03

*The training gave me a chance to meet and learn from other people working in laboratory research and clinical research. We shared our experiences, discussed challenges we face in our work, and learned from each other. I also became more comfortable communicating with other laboratory professionals and asking for advice when I need it. These interactions have helped me build good professional relationships and feel more connected to others working in research laboratories. I believe these connections will continue to support me in my career.*

*F, research laboratory scientist, Rwanda*

## T04

*The way the course was organized allowed the participants to **make hubs among themselves** and a buddy system on which participants could review and improve their peer tasks, apart from the mentors. **It opened a window for getting close to mentors and collaborators from other institutions/countries**. I now have **closer contact with partners from Uganda, Namibia, Cape Verde and Spain**, for the sake of that system.*

*M, study coordinator and junior researcher, Mozambique*

## T05

*The consortium allows me to **meet with other researchers and build a new network**. I also met with senior researchers with whom I am still in contact**. I met new partners and am still working some of them.***

*M, junior research scientist, Burkina Faso*

## T06

*Not only have I **moved into a scientific career**, but I have also drafted my first manuscript as the first author.*

*M, study coordinator and junior researcher, Mozambique*

## L01

*PAMAFRICA was most valuable because it built sustainable institutional capacity, not just individual skills, while creating the networks and track record needed to attract and lead future research.*

## L02

*PAMAFRICA could also have created more structured opportunities for trained staff to **transition into independent investigators, study leaders and mentors**, and for training materials and expertise to be embedded within institutional and academic programmes. This would have complemented the project’s strong focus on clinical-trial capacity and postgraduate training.*

## L03

*The **absence of dedicated infrastructure funding** limited the extent to which the capacity developed through PAMAFRICA could be institutionalised and sustained. While the project was highly effective in building human capacity through training, mentorship and clinical-trial experience, **additional investment in laboratories, clinical research facilities, equipment, research pharmacies, data systems and other core infrastructure would have enabled [our institution] to accommodate more studies and undertake more complex trials independently**.*

## L04

*There is scarcity of funding available for infrastructure building. So any opportunity to do so will improve significantly the sites’ ability to accommodate more trials as this is needed for **long-term maintenance of staff and proficiency**. If no one want to build infrastructure**, it will be challenging for the sites to reach critical size where than can diversify their portfolio to help them survive**.*

## L05

*Infrastructure capacity-building could have better strengthened institutional capacity through **greater investment in sustainable, core research infrastructure** rather than project-specific needs alone. This could include upgrading clinical research facilities, laboratories, research pharmacies, data-management and IT systems, and essential equipment, together with adequate maintenance, calibration and replacement plans. **Infrastructure investments should also be aligned with the institution’s longer-term research priorities** so that they can support multiple studies and programmes after PAMAFRICA ends. Where possible, **shared platforms and facilities** could be developed to serve several research teams and partners, increasing efficiency and institutional readiness.*

### Student survey

This survey is designed to gather information about capacity-building activities organised under the **PAMAfrica programme**, co-funded by the second European & Developing Countries Clinical Trials Partnership programme (EDCTP2), supported by the European Union, and the Swedish International Development Cooperation Agency (Sida). It is intended to provide insights into the impact of these activities, to inform future capacity-building work carried out by members of the PAMAfrica consortium and others working to strengthen clinical research capacity in sub-Saharan Africa.

This survey will take approximately 15 minutes to complete. The results will be analysed to capture key lessons from the programme and will be included in an upcoming academic paper. All information provided will be treated as **confidential**; no comments included in published outputs will be attributed to any individual.

Please be as **open and honest** as possible – constructive criticism is very helpful. **You do not have to complete every free-text box**, but specific details and your personal reflections can be very useful to us.

1. I am happy for the information I provide to be shared with members of the PAMAfrica consortium and EDCTP, and included in published outputs, without attribution to me

- ○ Yes
- ○ No

2. I am happy to be contacted for clarification of comments or to provide additional information if necessary

- ○ Yes
- ○ No

#### Section 1: About you

3. Surname

4. Forenames

5. Gender

- ○ Male
- ○ Female
- ○ Other
- ○ Prefer not to say

6. Contact email

7. Current role/job title

8. Current institution/employer

9. Country you were based in during your master's/PhD

[ ]

10. Institution/employer at time of capacity-building

- ○ Same
- ○ Other (please specify)

[ ]

11. Project you were part of

- ○ PAMAfrica
- ○ SINDOFO

12. Capacity-building activities undertaken

- ○ Master's
- ○ PhD

#### Section 2: About your PhD/master's training and subsequent work

##### 13. Did you complete your PhD/master’s?

- ○ Yes
- ○ Not yet but plan to do so
- ○ No

##### 14. If yes, when did you complete your master's/PhD?

##### 15. If no, why did you not complete your PhD/master’s?

- ○ Time pressures/competing priorities
- ○ Lack of relevance
- ○ Poor quality of programme
- ○ Poor quality of delivery
- ○ Programme was too demanding
- ○ Another professional opportunity arose
- ○ Other (please specify)

##### 16. Has your PhD/master's followed its **original timetable**?

- ○ Yes
- ○ No

##### 17. If no, why was it delayed?

- ○ Because of factors related to the **overall research programme**
- ○ Because of delays agreeing my **learning/research plan**
- ○ Because of delays in access to **research materials** (e.g. reagents, equipment)
- ○ Because of delays in **research approvals**
- ○ Because of delays at my **institution** (e.g. contracting)
- ○ Because of **external factors** outside my control (e.g. weather, outbreaks)
- ○ Because of factors related to my **professional life** (e.g. workload, competing priorities)
- ○ Because of factors related to my **personal circumstances** (e.g. illness, career break)
- ○ Other (please specify)

18. How has your **career developed** since you completed your master's/PhD? (*please check all that apply)*
(*If you have concrete short-term plans relating to your career development, please answer according to your anticipated new position*)

- ☐ I have continued to work for the **same institution/employer**
- ☐ I have moved to a **new institution/employer** but my work is still focused on **infectious diseases**
- ☐ I have moved to a **new institution/employer** and work in a **different area**
- ☐ I am working in the **same country**
- ☐ I am working in a **different country** but remain in **sub-Saharan Africa**
- ☐ I am temporarily working **outside sub-Saharan Africa** but **intend to return**
- ☐ I am **no longer working in sub-Saharan Africa**
- ☐ I am currently **not in paid employment**
- ☐ I have begun a **higher degree** (e.g. PhD)
- ☐ I have been **promoted** or obtained a **more senior position** elsewhere

19. Please provide a **brief summary of your career** since you completed your PhD/master’s, including any short-term future plans.
*(If you have not yet completed your PhD/master’s, please briefly describe your future career plans)*

#### Section 3: Impacts on your personal and professional development

*Please indicate the extent to which you agree with the following statements*

*· 1. Disagree completely*
*· 2. Disagree a little*
*· 3. Neither disagree nor agree*
*· 4. Agree a little*
*· 5. Agree completely*
*· 6. Unsure/not relevant/prefer not to answer*

**3.1 Knowledge** (“I learned about…”)

20. I gained **new knowledge**

21. I have **used this new knowledge** in my professional life

22. *Please provide further details of how you have used new knowledge in your professional life*

**3.2 Skills** (“I learned how to…”)
*(by skills, we mean the ability to perform practical or technical tasks relevant to your role)*

23. I gained **new technical/practical skills**

24. I have **applied** these new technical/practical skills in my professional life

25. I learned **other useful workplace skills** *(e.g. general digital skills, project management, self-organisation)*

26. I have **applied** these workplace skills in my working life

27. *Please provide further details of how you have applied technical or other workplace skills in your professional life*

**3.3 Contacts and networking**

28. I gained access to **scientific and/or technical experts**

29. I encountered **new methods or ways of working**

30. I expanded my **circle of support**

31. I identified a **new mentor or professional adviser**

32. I learned about the experiences of people **working in different settings**

33. I developed a **new collaboration**

34. I strengthened my **peer support network**

35. *Please provide further details of how capacity building enhanced your scientific networks*

##### 3.4 Personal growth and development

36. I improved my **interpersonal/communications skills**

37. I have become **more confident** in my workplace

38. I am now more **motivated**

39. I am now **more open to new ways of doing things**

40. I now **reflect more** on my professional practice

41. I am more able to take on a **leadership role**

42. *Please provide further details about impacts on your personal growth and development*

##### 3.5 Performance and progression

43. The capacity building has helped me to **perform my job more effectively**

44. *Please provide further details*

45. The capacity building **contributed to my career advancement**

46. *Please provide further details*

47. The capacity building has helped me to have **more impact in my scientific field** (e.g. increased H-index, advisory role, invited presentation).

48. *Please provide further details*

49. The capacity building helped me become a **co-author** on one or more scientific outputs.

50. The capacity building helped me make contributions to new **grant applications**.

51. The capacity building helped me become a **first or last author** on scientific outputs (e.g. academic papers or policy reports).

52. The capacity building has made it more likely that I will **continue to work in sub-Saharan Africa.**

53. The capacity building has made it more likely that I will continue to work on **infectious diseases.**

##### 3.6 Understanding of research

54. I gained a deeper understanding of **what scientific careers involve**

55. I gained a deeper understanding of **how new drugs are developed**

56. I gained a deeper understanding of how **other pharmaceutical products**, such as vaccines and diagnostics, are developed

57. I gained a deeper understanding of the **role of industry** in new drug development

**I feel more confident in my ability to:**

58. **Design** a research project

59. **Plan and manage** a scientific project

60. **Collect and analyse data**

61. Conduct research **ethically and responsibly**

62. **Collaborate** and work as part of a **scientific team**

63. Apply for **grant funding**

64. **Communicate** my research findings to different audiences

65. Engage with **policymakers**

66. Engage with **communities**

##### 3.7 Diffusion of knowledge/skills

67. I have been able to **pass on new scientific or technical knowledge/skills** to colleagues

68. To how many?

- ○ 1
- ○ 2-4
- ○ 5-10
- ○ 11-50
- ○ >50

69. I have not yet passed on new scientific technical knowledge or skills to colleagues but **plan to do so**

70. My colleagues have **benefited in other ways**

71. *Please describe how you have shared knowledge or skills, or other ways in which your colleagues have benefited*

#### Section 4A My PhD/master’s experience

72. The training and mentoring I received fully **met my needs**

73. I received all the **support** I needed before, during and after my master’s/PhD

74. My master’s/PhD took into account my **personal circumstances**

75. I was satisfied with the **supervision** I received

76. I was satisfied with the **mentoring and careers support** I received

77. I **enjoyed** my master’s/PhD

78. *Please add any other comments you would like to make about your experience or suggest what improvements could be made*

#### Section 4B My scientific/technical training experience

*We would like to understand how useful you found the scientific/technical training courses you completed.*

79. The training covered **all the areas I wanted to know about**

80. The training activities were **well organised**

81. I received all the **support I needed** before, during and after the training activities

82. The training activities took into account my **personal circumstances**

83. Training was **well delivered** by the trainers/presenters

84. The **materials** provided were suited to my needs

85. I **enjoyed** the training activities

86. *Please add any other comments you would like to make about your training experience or suggest what improvements could be made*

#### Section 5: Additional information

87. If you would like to make any other general comments about your PhD/master's experience, including what you liked least and liked most, please add them below

88. Would you like to receive a copy of the manuscript on the lessons learned from PAMAfrica's capacity-building activities?

- ○ Yes
- ○ No

### Trainee survey

This survey is designed to gather information about capacity-building activities organised under the **PAMAfrica programme**, co-funded by the second European & Developing Countries Clinical Trials Partnership programme (EDCTP2), supported by the European Union, and the Swedish International Development Cooperation Agency (Sida). It is intended to provide insights into the impact of these activities, to inform future capacity-building work carried out by members of the PAMAfrica consortium and others working to strengthen clinical research capacity in sub-Saharan Africa.

This survey will take approximately 15 minutes to complete. The results will be analysed to capture key lessons from the programme and will be included in an upcoming academic paper. All information provided will be treated as **confidential**; no comments included in published outputs will be attributed to any individual.

Please be as **open and honest** as possible – constructive criticism is very helpful. You do not have to complete every free-text box, but specific details and your personal reflections can be very useful to us.

1. I am happy for the information I provide to be shared with members of the PAMAfrica consortium and EDCTP, and included in published outputs, without attribution to me

- ○ Yes
- ○ No

2. I am happy to be contacted for clarification of comments or to provide additional information if necessary

- ○ Yes
- ○ No

#### Section 1: About you

3. Surname

4. Forenames

5. Gender

- ○ Male
- ○ Female
- ○ Other
- ○ Prefer not to say

6. Contact email

7. Current role/job title

8. Current institution/employer

9. Institution/employer at time of capacity-building

- ○ Same
- ○ Other (please specify)

10. Country you were based in during your training

11. Project contributed to

- ○ PAMAfrica
- ○ SINDOFO

12. Training activities undertaken (*select all that apply)*

- ☐ Good Clinical Practice (GCP) online
- ☐ Good Clinical Practice (GCP) in-person
- ☐ Good Clinical Laboratory Practice (GCLP) online
- ☐ Good Clinical Laboratory Practice (GCLP) in-person
- ☐ Site quality management systems (QMS)
- ☐ Scientific writing
- ☐ Scientific management
- ☐ Ethics committee functions
- ☐ Microscopy
- ☐ Communication skills

#### Section 2: About your training and subsequent work

13. Did you complete the training (i.e. attend all sessions, complete all assignments)?

14. If you did not complete a training course, what was the main reason?

- ○ Time pressures/competing priorities
- ○ Lack of relevance
- ○ Level was not appropriate (too high or too low)
- ○ Poor quality of course content
- ○ Poor quality of delivery
- ○ Too demanding
- ○ Lack of internet access/mobile data
- ○ Personal reasons
- ○ Other (please specify)

15. **When did your training end**?

16. How has your **career developed** since you completed training?
*(please check all that apply)*

- ☐ I have continued to work for the **same institution/employer**
- ☐ I have moved to a **new institution/employer** but my work is still focused on **infectious diseases**
- ☐ I have moved to a **new institution/employer** and work in a **different area**
- ☐ I am working in the **same country**
- ☐ I am working in a **different country** but remain in **sub-Saharan Africa**
- ☐ I am temporarily working **outside sub-Saharan Africa** but **intend to return**
- ☐ I am **no longer working in sub-Saharan Africa**
- ☐ I am currently **not in paid employment**

#### Section 3: Impacts on your personal and professional development

*Please indicate the extent to which you agree with the following statements*

*· 1. Disagree completely*
*· 2. Disagree a little*
*· 3. Neither disagree nor agree*
*· 4. Agree a little*
*· 5. Agree completely*
*· 6. Unsure/not relevant/prefer not to answer*

**3.1 Knowledge** (“I learned about…”)

17. I gained **new knowledge**

18. I have **used this new knowledge** in my professional life

19. *Please provide further details of how you have used new knowledge in your professional life*

**3.2 Skills** (“I learned how to…”)
*(by skills, we mean the ability to perform practical or technical tasks relevant to your role)*

20. I gained **new technical/practical skills**

21. I have **applied** these new technical/practical skills in my professional life

22. I learned **other useful workplace skills** *(e.g. general digital skills, project management, self-organisation)*

23. I have **applied** these workplace skills in my working life

24. *Please provide further details of how you have applied technical or other workplace skills in your professional life*

**3.3 Contacts and networking**

25. I gained access to **scientific and/or technical experts**

26. I encountered **new methods or ways of working**

27. I expanded my **circle of support**

28. I identified a **new mentor or professional adviser**

29. I learned about the experiences of people **working in different settings**

30. I developed a **new collaboration**

31. I strengthened my **peer support network**

32. *Please provide further details of how capacity building enhanced your scientific networks*

##### 3.4 Personal growth and development

*Please consider the extent to which the training **directly affected** these different aspects of your personal development.*

33. I improved my **interpersonal/communications skills**

34. I have become **more confident** in my workplace

35. I am now more **motivated**

36. I am now **more open to new ways of doing things**

37. I now **reflect more** on my professional practice

38. I am more able to take on a **leadership role**

39. *Please provide further details about impacts on your personal growth and development*

##### 3.5 Performance and progression

40. The capacity building has helped me to **perform my job more effectively**

41. *Please provide further details*

42. The capacity building **contributed to my career advancement**

43. *Please provide further details*

44. The training helped me become an **author** of or **contributor** to scientific outputs (e.g. academic papers or policy reports).

45. The training has made it more likely that I will **continue to work in sub-Saharan Africa.**

46. The training has made it more likely that I will continue to work on **infectious diseases.**

##### 3.7 Diffusion of knowledge/skills

47. I have been able to **pass on new scientific or technical knowledge/skills** to colleagues

48. To how many?

- ○ 1
- ○ 2-4
- ○ 5-10
- ○ 11-50
- ○ >50

49. I have not yet passed on new scientific/technical knowledge or skills to colleagues but **plan to do so**

50. My colleagues have **benefited in other ways**

51. *Please describe how you have shared knowledge or skills, or other ways in which your colleagues have benefited*

#### Section 4A My training experience

52. The training covered **all the areas I wanted to know about**

53. The training activities were **well organised**

54. I received all the **support** I needed before, during and after the training activities

55. The training took into account my **personal circumstances**

56. The training was **well delivered** by the course presenters/trainers

57. The **materials** provided were suited to my needs

58. I **enjoyed** the training activities

59. *Please add any other comments you would like to make about your experience or suggest what improvements could be made*

#### Section 5: Additional information

60. If you would like to make any other general comments about your training experience, including what you liked least and liked most, please add them below

61. Thank you for completing this survey. Would you like to receive a copy of the manuscript on the lessons learned from PAMAfrica's capacity-building activities

- ○ Yes
- ○ No

### Institutional leader survey

This survey is intended for institutional heads and/or principal investigators involved in the **PAMAfrica programme**, co-funded by the second European & Developing Countries Clinical Trials Partnership programme (EDCTP2), supported by the European Union, and the Swedish International Development Cooperation Agency (Sida). It is designed to gather information about how capacity-building activities organised through the PAMAfrica programme have contributed to **institutional research capacity**. These insights will inform future capacity-building work carried out by members of the PAMAfrica consortium and others working to strengthen clinical research capacity.

Capacity building covers two areas: **infrastructural** and **human resource (HR)** capacity building. PAMAfrica has mostly supported **HR capacity-building activities.** Please consider the impact that this form of capacity building has had on your overall **institutional capacity** (broadly defined as the ability of institutions to plan, lead and conduct high-quality research, and manage research projects).

This survey will take approximately 15 minutes to complete. The results will be analysed to capture key lessons from the programme and will be included in an upcoming publication. All information provided will be treated as **confidential**; no comments included in summary reports will be attributed to any individual.

Please be as **open and honest** as possible – constructive criticism is very helpful. You do not have to complete every free-text box, but specific details and your personal reflections can be very useful to us.

#### Consent

1. I am happy for the information I provide to be shared with members of the PAMAfrica consortium and EDCTP, and included in published outputs, without attribution to me

- ○ Yes
- ○ No

2. I am happy to be contacted for clarification of comments or to provide additional information if necessary

- ○ Yes
- ○ No

#### Section 1: About you and your role

3. Surname

4. Forenames

5. Gender

- ○ Male
- ○ Female
- ○ Other
- ○ Prefer not to say

6. Email

7. Current role/job title

8. Institution

9. Country

10. Project that you were involved with

○ PAMAfrica

○ SINDOFO

#### Section 2: Project impacts on institutional capacity

*We would like to understand more about how the project's capacity-building activities have contributed to **institutional capacity building***

***Please indicate the extent to which you agree with the following statements***

▯ *1. Disagree completely*
▯ *2. Disagree a little*
▯ *3. Neither disagree nor agree*
▯ *4. Agree a little*
▯ *5. Agree completely*
▯ *6. Unsure/not relevant/prefer not to answer*

11. A thorough **needs assessment** at our institution fed into the design of capacity-building activities

12. The project's capacity-building activities were **essential to our ability to contribute to this project**

13. The project's capacity-building activities made a **significant contribution to our overall capacity**

14. The project’s capacity-building activities contributed to **changes in institutional processes or systems**

15. The project contributed to **improvements in our institutional capacity** in the following functions *(please check all that apply):*

- ☐ Laboratory analyses and management
- ☐ Research on human subjects/clinical trial unit management
- ☐ Data collection and management
- ☐ Participant safety
- ☐ Ethics and regulatory compliance
- ☐ Financial/grants management
- ☐ Administration/project management
- ☐ Community engagement
- ☐ Policymaker engagement
- ☐ Data analysis and publication
- ☐ Research leadership, protocol development and study design
- ☐ Dissemination and policymaker engagement
- ☐ Communication with sponsors/partners
- ☐ Other (please specify)

16. Capacity building helped us: *(please check all that apply)*

- ☐ Improve the **diagnostic capacities** of our laboratories
- ☐ Improve Good Clinical Laboratory Practice **(GCLP) standards**
- ☐ Achieve **laboratory accreditation**
- ☐ Improve Good Clinical Practice **(GCP) standards**
- ☐ Achieve Good Clinical Practice **(GCP) certification**
- ☐ Other (please specify)

#### Section 3: Longer-term impacts and sustainability

##### 3.1 Impacts on institutional activities

*We would like to understand what **impact** the project's capacity building has had on your institution*

**Capacity building has helped us to:**

17. Make greater contributions to **other projects we were working on**

If possible, please add specific details

18. Participate in **additional projects**

If possible, please add specific details

19. Develop **new collaborations**

If possible, please add specific details

20. Attract **additional funding** for research studies

If possible, please add specific details

21. Take on a **leadership role** in a wider research studies

If possible, please add specific details

22. Engage with **policymakers and/or industry partners**

If possible, please add specific details

23. Manage **large research grants**

If possible, please add specific details

24. Enhance the quality of our **postgraduate training** (if applicable)

If possible, please add specific details

25. Increase our scientific productivity by **publishing more papers**

If possible, please add specific details

26. Conduct more research on diseases or in areas identified as **national priorities**

If possible, please add specific details

##### 5.2 Sustainability of institutional competencies

*We would like to understand whether institutional capacity has been **sustained after the project**, how this has been achieved, and the obstacles you faced.*

27. We have been able to **sustain enhanced institutional competencies** after the project

28. We have **<u>not</u> been able to sustain capacity** in the following areas:

- ☐ Laboratory analyses and management
- ☐ Research on human subjects/clinical trial unit management
- ☐ Data collection and management
- ☐ Participant safety
- ☐ Ethics and regulatory compliance
- ☐ Financial/grants management
- ☐ Administration/project management
- ☐ Community engagement
- ☐ Policymaker engagement
- ☐ Data analysis and publication
- ☐ Research leadership, protocol development and study design
- ☐ Dissemination and policymaker engagement
- ☐ Communication with sponsors/partners
- ☐ Other (please specify)

29. To what extent have the following factors enabled you to **sustain enhanced institutional competencies**?

| | Contribution |
| --- | --- |
| Cutting costs in other areas/economising | |
| Enhanced central institutional support | |
| Flexible use of existing funding | |
| Forward-looking planning to ensure financial sustainability | |
| Development of alternative funding streams (e.g. commercial services) | |
| Sourcing local public/government or philanthropic funding | |

Other (please specify)

30. To what degree have the following factors **undermined your ability to sustain enhanced institutional** competencies?

| | Importance |
| --- | --- |
| Lack of core financial support | |
| Loss of key staff/retention challenges | |
| Inability to recruit/attract suitably qualified staff | |
| Lack of institutional support | |
| Lack of follow-on projects | |
| Limited equipment/infrastructure | |
| Inadequate strategic/financial planning | |
| Reduced project funding opportunities | |
| Difficulties sourcing research materials/equipment | |
| Lack of access to new technologies | |
| Insufficient community support | |
| Changing epidemiology/health priorities | |

Other (please specify)

#### Section 4: Enhancing capacity-building support

*We would value your feedback on (1) the project's approach to capacity building and (2) capacity-building efforts more generally*

##### 4.1 PAMAfrica capacity building

31. What aspects of the project’s capacity-building activities were **most useful** from an institutional perspective?

32. How could the project’s capacity-building activities have been made **more useful** from an institutional perspective?

33. To what extent did the absence of **infrastructure funding** limit institutional capacity building?

##### 4.2 Capacity building in general

34. In your opinion, how could **HR capacity-building activities** better support strengthening of institutional capacity?

35. In your opinion, how could **infrastructure capacity-building activities** better support strengthening of institutional capacity?
